# Confidence-Guided AI Primary Reading of Lung Cancer Screening CT: Clinical Validation of No Significant Change Determinations

**DOI:** 10.64898/2026.12.29.26371441

**Authors:** Claudia I. Henschke, Rowena Yip, Artit Jirapatnakul, Ricardo S. Avila, Karthik Krishnan, Kyle Myers, Abhishek Markad, Rajesh Shindhe D, Sabrina Leo, Domenic DiNatale, Natela Paksashvili, Min Liang, Akmaral Ainakulova, Qin Peng, Alexandra Panina, David F. Yankelevitz

## Abstract

**Background:** Most annual lung cancer screening CT examinations show no clinically significant nodule change, yet each requires detailed radiologist reassessment.

**Purpose:** To evaluate whether an artificial intelligence primary reading system, the I-ELCAP Automated Image Reading System–No Significant Change (AIRS-NSC), can identify follow-up screening CT examinations without clinically significant nodule change.

**Materials and Methods:** In this retrospective analysis, lung screening participants with a first low-dose CT examination between January 2 and July 2, 2024, and a follow-up examination at least 90 days later were randomly selected. AIRS-NSC analyzed each follow-up examination resulting in a high or low-confidence analysis determination. If high-confidence, the scan was classified as containing significant nodule change (new/significantly growing/resolved nodule) or no significant change. Low-confidence and significant-change examinations were referred for radiologist review. The reference standard was the clinical interpretation by two radiologists, with senior radiologist adjudication of discrepancies with AIRS-NSC. Outcomes were the proportion of examinations classified as high-confidence no significant change and the proportion with missed significant change. Exact binomial 95% CIs were calculated.

**Results:** Of 1,051 participants, 1,006 were evaluable (537 women; median age=64 years[IQR, 58–69]). AIRS-NSC classified 479 of 1,006 examinations (47.6%; 95% CI: 44.5%–50.8%) as having no significant nodule change with high-confidence, missing significant change in one examination (0.1%; 95% CI: 0.003%–0.6%). Among high-confidence examinations, AIRS-NSC correctly classified 99.1% (106/107; 95% CI: 94.9%–100%) of examinations with significant nodule change and 65.7% (478/728; 95% CI: 62.1%–69.1%) of those without significant change, as determined by radiologists. Post hoc analysis showed that the single miss could be corrected using existing AIRS-NSC outputs. Both screen-detected lung cancers exhibiting significant nodule growth occurred in low-confidence examinations referred for radiologist review.

**Conclusion:** An artificial intelligence primary reading system reliably established the absence of clinically significant nodule change in nearly half of lung cancer screening CT examinations.

## Introduction

Low-dose CT (LDCT) screening has demonstrated the ability to reduce lung cancer mortality, and screening programs are increasingly being implemented worldwide (1). An important challenge in these programs is the interpretation of repeated examinations over many years. Most annual follow-up examinations show no clinically significant lung nodule changes (2, 3), yet each requires careful radiologist review to identify nodule changes. A reliable method for identifying examinations without significant interval nodule change could substantially reduce this workload.

Most artificial intelligence (AI) applications in thoracic imaging have focused on detecting or classifying abnormalities on individual CT examinations (4–8). AI primary reading of annual lung cancer screening examinations represents a different approach (9–12). Rather than determining whether an examination is normal, the objective is to determine whether clinically significant nodule change has occurred since the preceding examination and whether that determination can be made with sufficiently high-confidence (13–15). An incorrectly identified change (false positive) results in the traditional radiologist review, adding no additional risk to the screening participant. However, a nodule change false negative could let nodule size change go unrecognized, potentially adding substantial cancer treatment delay risk(2).

Recent developments in mammography screening provide a precedent for this approach. Large prospective studies have evaluated AI-supported and partially autonomous reading, including strategies in which selected low-risk examinations do not undergo radiologist interpretation (16, 17). Similarly, a recent consensus statement from the International Society for Strategic Studies in Radiology emphasized the potential for AI to transform image interpretation and clinical workflows while maintaining diagnostic reliability (18).

The International Early Lung Cancer Action Program (I-ELCAP)(1, 19, 20) Automated Image Reading System–No Significant Change (AIRS-NSC) system was developed to address this task. The system evaluates successive LDCT examinations for clinically significant nodule change and assesses computational analysis confidence. Examinations with possible significant change or insufficient confidence are referred for radiologist review while cases where AI found no significant change with high-confidence do not need a detailed review of nodule status. The transparency of these processes allows the underlying reasons for low-confidence determinations, as well as incorrect high-confidence determinations, to be investigated (21). In this retrospective clinical validation study, AIRS-NSC was evaluated using paired LDCT examinations from 1,051 lung screening participants. The primary objective was to determine the percent of follow-up scans that can correctly be classified by AI as having no significant nodule change and the percent of scans correctly finding significant lung nodule change.

## Materials and Methods

This retrospective analysis of a prospective study was approved by the institutional review board of the Icahn School of Medicine at Mount Sinai and was compliant with the Health Insurance Portability and Accountability Act. All participants provided written informed consent for the use of their clinical and imaging data for research.

Participants were selected randomly from the lung cancer screening program at the Icahn School of Medicine at Mount Sinai if they had undergone at least two LDCT examinations beginning with a first examination between January 2 and July 2, 2024. If > two examinations were performed during this period, the earliest consecutive pair of examinations was selected. Both annual repeat screening examinations and short-term follow-up examinations were eligible, provided that the interval between examinations was at least 90 days.

Following the I-ELCAP protocol (22), two radiologists read each screening scan, established the set of actionable nodule findings including 3D locations and bidimensional sizes, and set the recommended next scan time for each scan in accordance with the local screening recommendations. Recommendations for an additional evaluation unrelated to lung nodule size change, including those attributable to other pulmonary abnormalities or the need to return a participant to the annual screening schedule, were not considered evidence of clinically significant nodule change.

The AIRS-NSC system evaluated successive LDCT examinations through a series of computational processes that include lung and lung lobe segmentation, image registration, nodule detection, nodule segmentation, longitudinal nodule matching, and quantitative assessment of nodule change (23). The RSNA/QIBA CT Small Lung Nodule Profile volumetric lung nodule change criteria based on nodule size (24) was used to determine when lung nodule growth was significant (25, 26). AIRS-NSC was run on the post-baseline LDCT scan for each case, resulting in a high or low-confidence scan analysis determination and, if low-confidence was assessed, additional information on why. If a “high-confidence” analysis was established, AIRS-NSC indicated whether any of the following categories for nodule size change were found within a scan:

a. ≥ one new nodule.
b. ≥ one significantly growing lung nodule.
c. ≥ one resolved nodule.

If any of these conditions were found the scan was identified as having “Significant Change”, otherwise the scan was found to have “No Significant Change”.

Examinations classified as having significant change or as having low-confidence were considered examinations requiring radiologist review. Low-confidence determinations were retained in the evaluation of the overall clinical disposition of examinations because referral for radiologist review in these circumstances is an intended feature of the algorithm.

Discrepancies between what the two original lung screening radiologists found, and what AIRS-NSC high-confidence analysis found, were reviewed by a senior radiologist and a final significant change determination was made for each scan. The final set of data after this expert review adjudication formed the reference standard data for statistical performance analysis of AIRS-NSC. Note that AIRS-NSC is focused solely on the assessment of lung nodule change status and does not imply that radiologist evaluation for other thoracic abnormalities can be omitted.

The initial clinical reference standard was derived from interpretations of the LDCT examinations performed prospectively as part of routine clinical care. Each examination was initially interpreted by a radiology fellow and subsequently reviewed by a senior radiologist in accordance with the routine clinical reading process. Findings and management recommendations were recorded in a structured clinical database. In addition to the clinical interpretations and discrepancy reviews, all participants were followed for a two-year period to ascertain whether a new lung cancer had been diagnosed. This longitudinal assessment was intended to identify cancers that might have been missed by both AIRS-NSC and the radiologists.

The primary unit of analysis was the individual follow-up CT examination, with one examination pair contributed by each participant. The principal safety measure was the proportion of examinations classified with high-confidence as having no significant change in which clinically significant nodule change was present according to the reference standard. This measure, the false omission rate, directly addresses the clinical risk associated with omitting detailed radiologist reassessment of lung nodule status.

The principal measure of potential clinical efficiency was the proportion of evaluable examinations classified with high-confidence as having no significant change. Sensitivity and specificity for identifying clinically significant nodule change were additionally calculated among examinations for which AIRS-NSC provided a high-confidence classification. Exact two-sided binomial (Clopper–Pearson) 95% confidence intervals were calculated for the false omission rate, the proportion of evaluable examinations classified as high-confidence NSC, sensitivity, specificity, and positive and negative predictive values.

Reasons for low-confidence determinations and causes of discrepancies between AIRS-NSC and the clinical reference standard were summarized using frequencies and proportions. Examinations for which the algorithm could not provide a classification were distinguished from examinations assigned a low-confidence classification. All statistical analyses were performed with R software (v4.5.2; R Foundation, Vienna, Austria).

## Results

A total of 1,051 screening participants were randomly selected and met the entrance criteria. 45 of these cases were excluded as shown in **Figure 1**. The final evaluable population consisted of 1,006 participants, each contributing one examination pair. Participant characteristics and examination intervals are summarized in **Table 1**.

**Figure 1:**
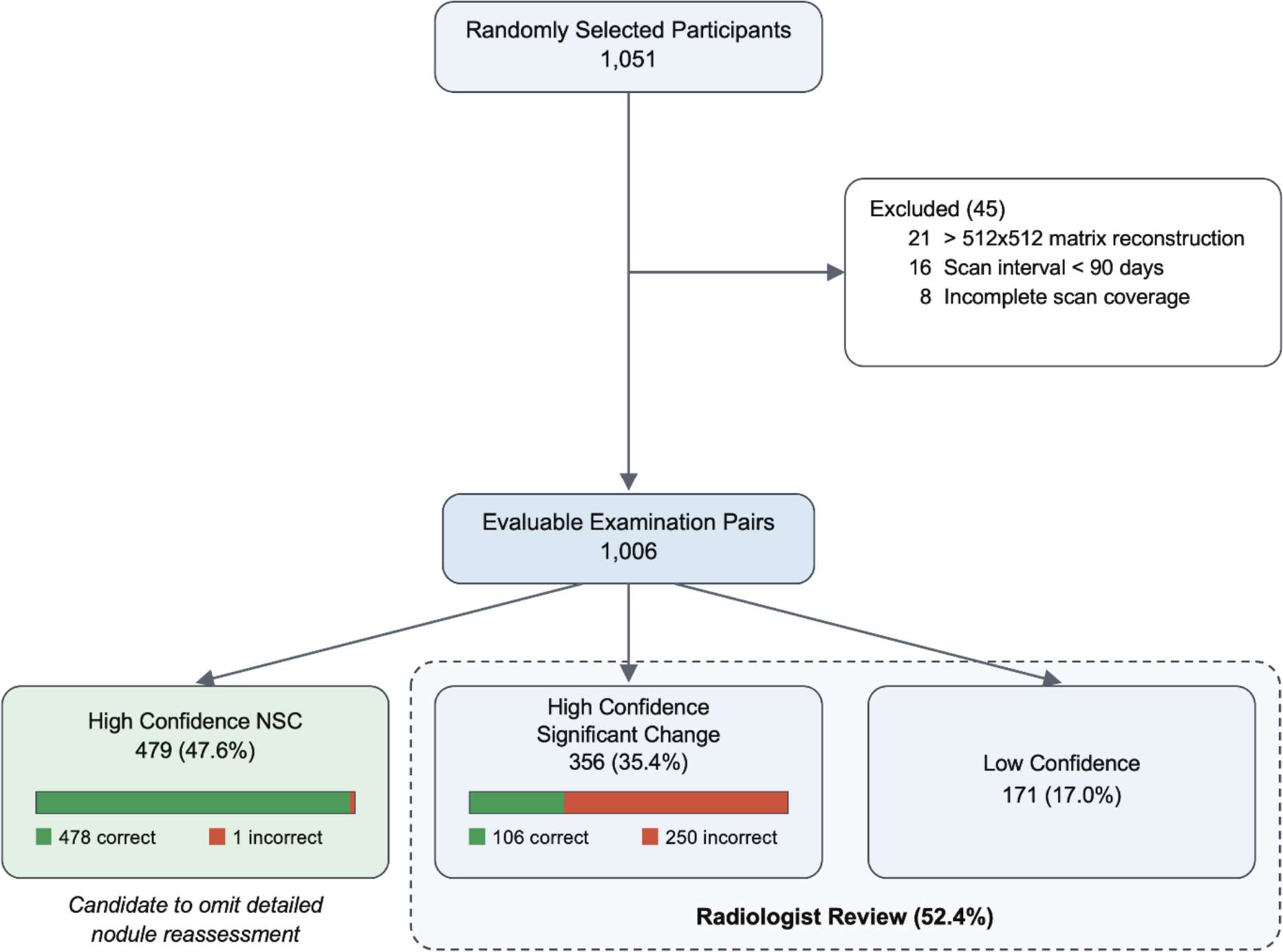
Study population and clinical disposition of evaluable examinations.

**Table 1:** Lung screening participants’ characteristics.

| **Characteristics** | **N** | **(%)** |
|---|---|---|
| Sex |  |  |
| Male | 469 | (46.6%) |
| Female | 537 | (53.4%) |
| Age (y)* | 64 (58-69) |  |
| Smoking status |  |  |
| Never | 105 | (10.4%) |
| Former | 494 | (49.1%) |
| Current | 407 | (40.5%) |
| Pack-years of smoking | 25.0 (11.8-40.0) |  |
| BMI (kg/m<sup>2</sup>)* | 27.1 (23.3-31.3) |  |
| Race |  |  |
| White | 465 | (46.2%) |
| Black or African American | 204 | (20.3%) |
| Asian | 37 | (3.7%) |
| Other | 300 | (29.8%) |

\*median (IQR)

The scan level performance of AIRS-NSC in this study is summarized in **Table 2**. Of the 1,006 evaluable examinations, 835 (83.0%; 95% CI, 80.5%–85.3%) were found by AIRS-NSC to have been analyzed with high-confidence and 171 (17.0%) were found to have been analyzed with low-confidence. Of the 107 high-confidence scans where radiologists confirmed significant nodule change, AIRS-NSC correctly identified change in 106/107 (99.1%; 95% CI, 94.9%– 100%) scans with 1/107 (0.9%) of scans resulting in a false negative. Thus 0.9% was the observed false omission rate. **Figure 2** shows this nodule, which was a false negative for growth, that appeared on the follow-up scan and was missed. However, on the subsequent scan, which was not part of the study, the nodule had mostly resolved. Of the 728 high-confidence scans where radiologists determined that no significant nodule change was present, AIRS-NSC correctly classified 478/728 (65.7%; exact 95% CI, 62.1%–69.1%) of scans as having no significant nodule change with 250/728 (34.3%; exact 95% CI, 30.9%–37.9%) of scans incorrectly identified as having significant change (i.e. a false positive). Also from the 835 high-confidence scans, AIRS-NSC correctly classified no significant change for 478/479 (99.8%; 95% CI, 98.8%–100%) scans, and correctly classified 106/356 (29.8%; 95% CI, 25.1%–34.8%) scans as having significant nodule change.

**Figure 2:**
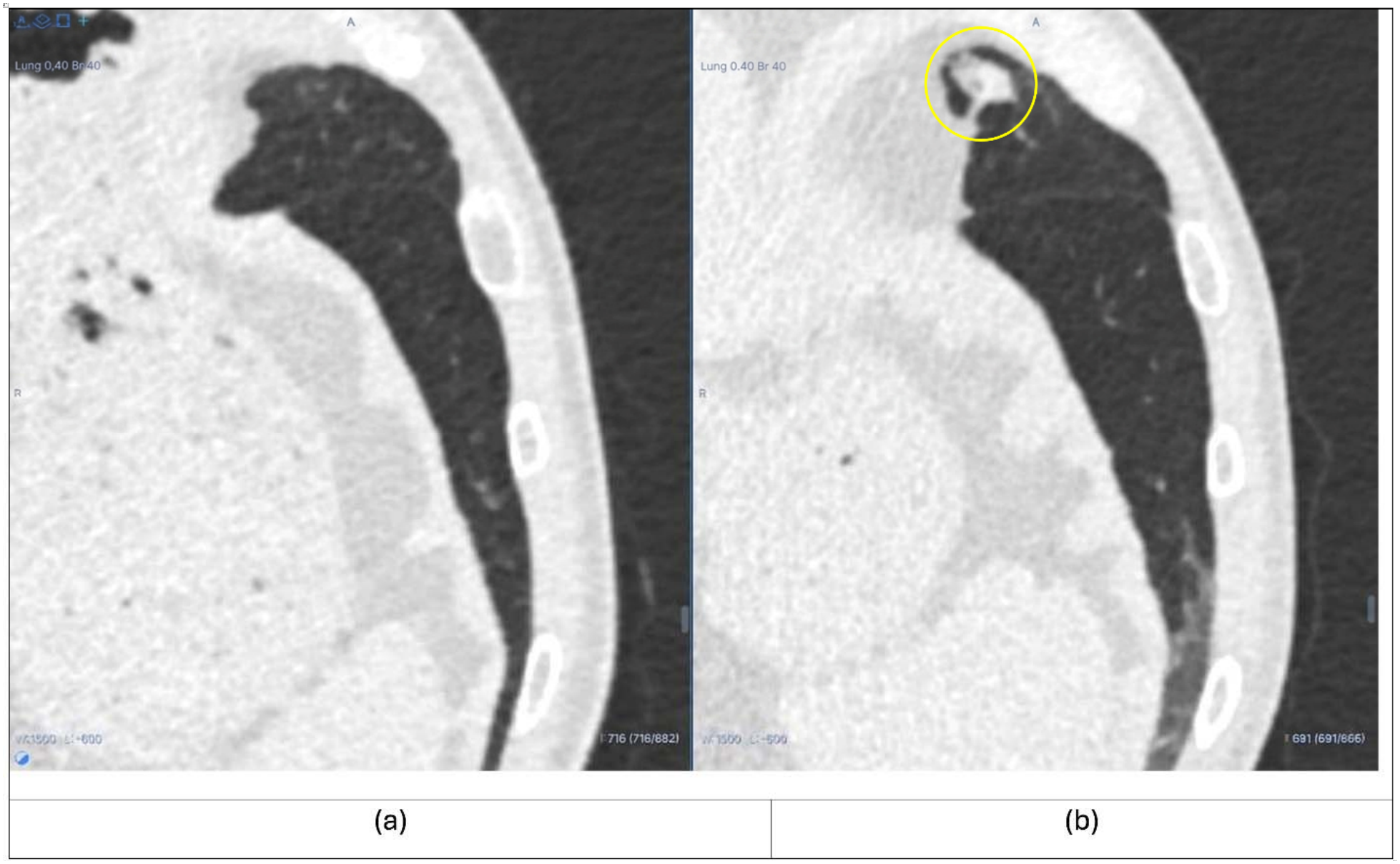
The only false negative scan identified in the study, where the AIRS-NSC algorithm did not indicate significant change of a nodule between the first (a) and second (b) scans. Axial image (b) is was acquired 392 days later. On the second scan, the nodule measured 14.1 mm x 7.1 mm.

**Table 2:** Classification of AIRS-NSC results against the reported clinical reference standard.

| **Clinical reference** | **AI: NSC** | **AI: significant change** | **Total** |
|---|---|---|---|
| No Significant Change | 478 | 250 | 728 |
| Significant Change | 1 | 106 | 107 |
| Total | 479 | 356 | 835 |

When considering all 1,006 lung cancer screening scans needing review, 356/1,006 examinations (35.4%) would have been referred for radiologist reassessment of lung nodule change status due to AIRS-NSC observed change(s), 171/1,006 (17.0%) would have been referred for radiologist reassessment of lung nodule change status due to a low-confidence analysis, and 479/1,006 (47.6%; 95% CI, 44.5%–50.8%) would have been candidates for omission of detailed nodule size change reassessment. Thus, this retrospective study analysis indicates that 47.6% of lung screening scans would not need nodule reassessment review and 52.4% of scans would, with one false-negative nodule change scan occurring. The single discordant examination resulted from incorrect segmentation of a nodule near the diaphragm, yielding a measured volume below the algorithm’s detection threshold. This false negative error can be easily fixed in the future using the quantitative data calculated from multiple AIRS-NSC pipeline modules.

Analyzing outcomes revealed that the study contained two confirmed screen detected lung cancers found due to significant nodule size growth within the 1,006 evaluable lung scan pairs. Both scans were flagged for careful radiologist review due to AIRS-NSC having “low-confidence” in the analysis, one due to finding a part-solid nodule which has known poor performance quantifying solid component size changes and the other due to difficulty in matching nodules. **Table 3** indicates the nodule detection sensitivity performance for nodules ≥ 4 mm, by consistency, in three parts: (A) previously seen nodules; (B) new nodules; and (C) all nodules. The detection numbers in **Table 3** are after the false positive reduction step, which includes discarding nodules whose volume was below <11 mm³.

**Table 3:** Nodule detection sensitivity performance for nodules ≥ 4 mm, by consistency, for (A) previously seen nodules noted on both the baseline and follow-up scans, (B) new nodules noted for the first time on the follow-up scan, and (C) all nodules present on the follow-up scan (previously seen and new). In part C, nodules of other consistency are included under solid.

| **Consistency** | **Nodules** |
|---|---|
| **A. Previously seen nodules (noted on both the baseline and follow-up scans)** |  |
| **All** | **341/347 (98.3%)** |
| Solid | 277/283 (97.9%) |
| Nonsolid | 45/45 (100%) |
| **B. New nodules (noted for the first time on the follow-up scan)** |  |
| **All** | **42/47 (89.4%)** |
| Solid | 32/34 (94.1%) |
| Nonsolid | 9/12 (75.0%) |
| **C. All nodules on the follow-up scan (previously seen and new)** |  |
| **All** | **383/394 (97.2%)** |
| Solid | 315/323 (97.5%) |
| Nonsolid | 54/57 (94.7%) |
| Part-solid | 14/14 (100%) |

The study data also indicates that AIRS-NSC could have improved the clinically significant nodule detection sensitivity of the original radiological readers. 60/356 (16.9%) high confident follow-up scans were found to by AIRS-NSC to have a clinically significant lung nodule that needed to be tracked. Example cases from this study help illustrate AIRS-NSC performance. **Figure 3** shows a case from the study where a new nodule appeared on follow-up whereas **Figure 4** shows a case where a nodule grows significantly. **Figure 5** shows a difficult false-positive lung nodule which was ultimately determined to be due to a mucoid impaction and not a lung nodule.

**Figure 3:**
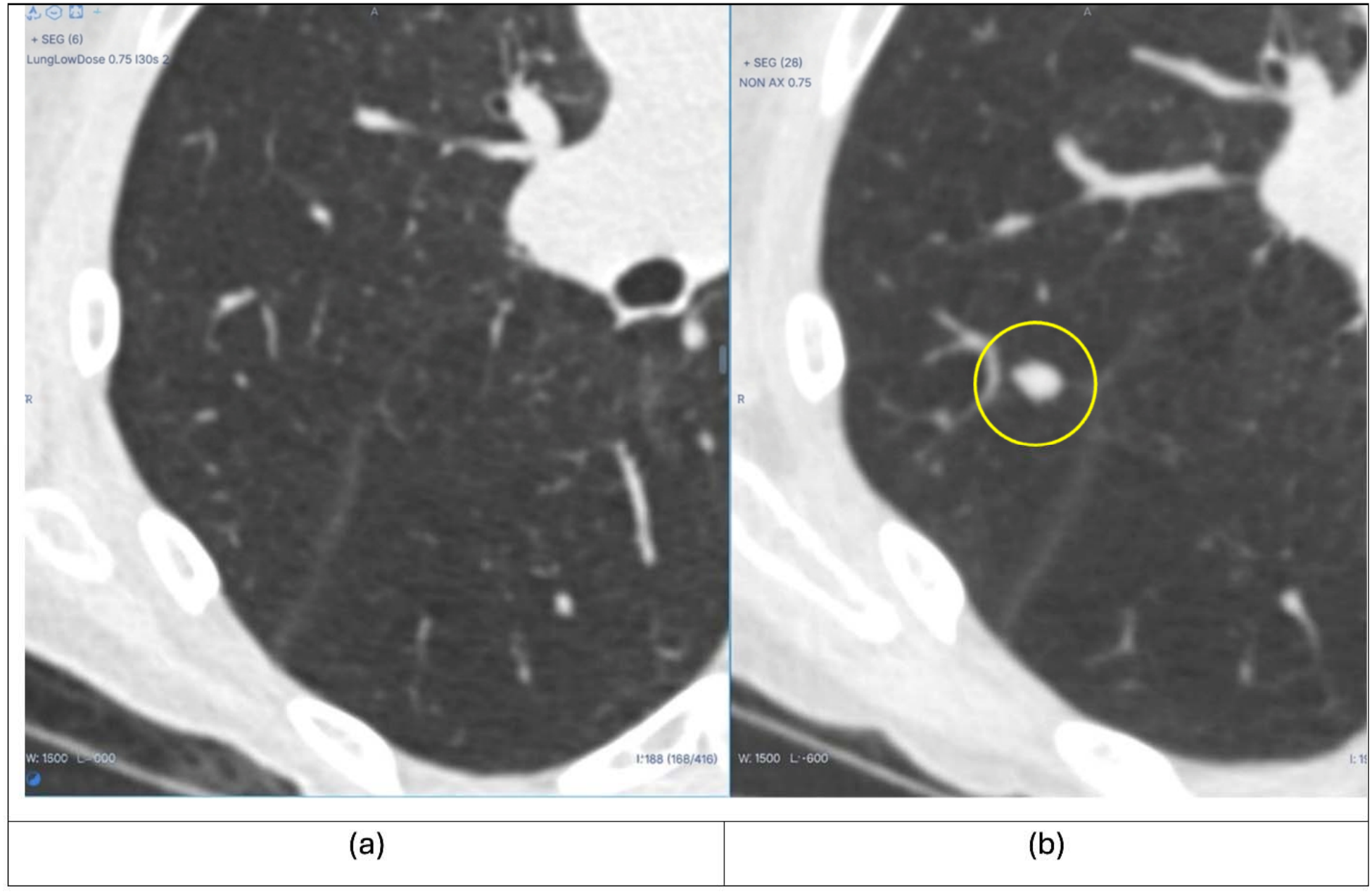
Example of a correctly identified new nodule case. Central axial image through the nodule is shown; there were 399 days between the first (a) and second (b) CT scans.

**Figure 4:**
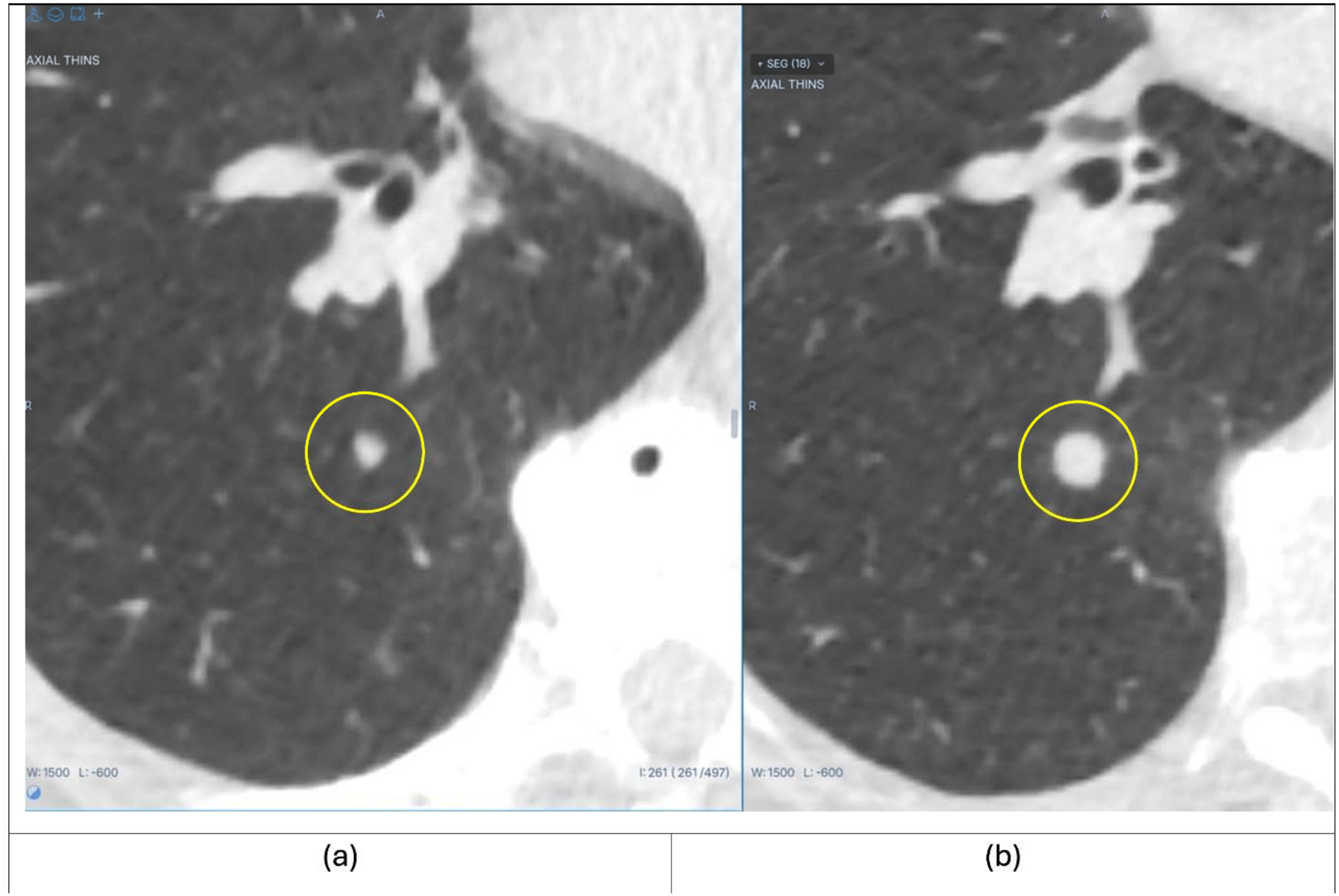
Example of a correctly identified nodule case with significant growth. Central axial slice through the nodule is shown, there were 158 days between the first (a) and second (b) CT scans.

**Figure 5:**
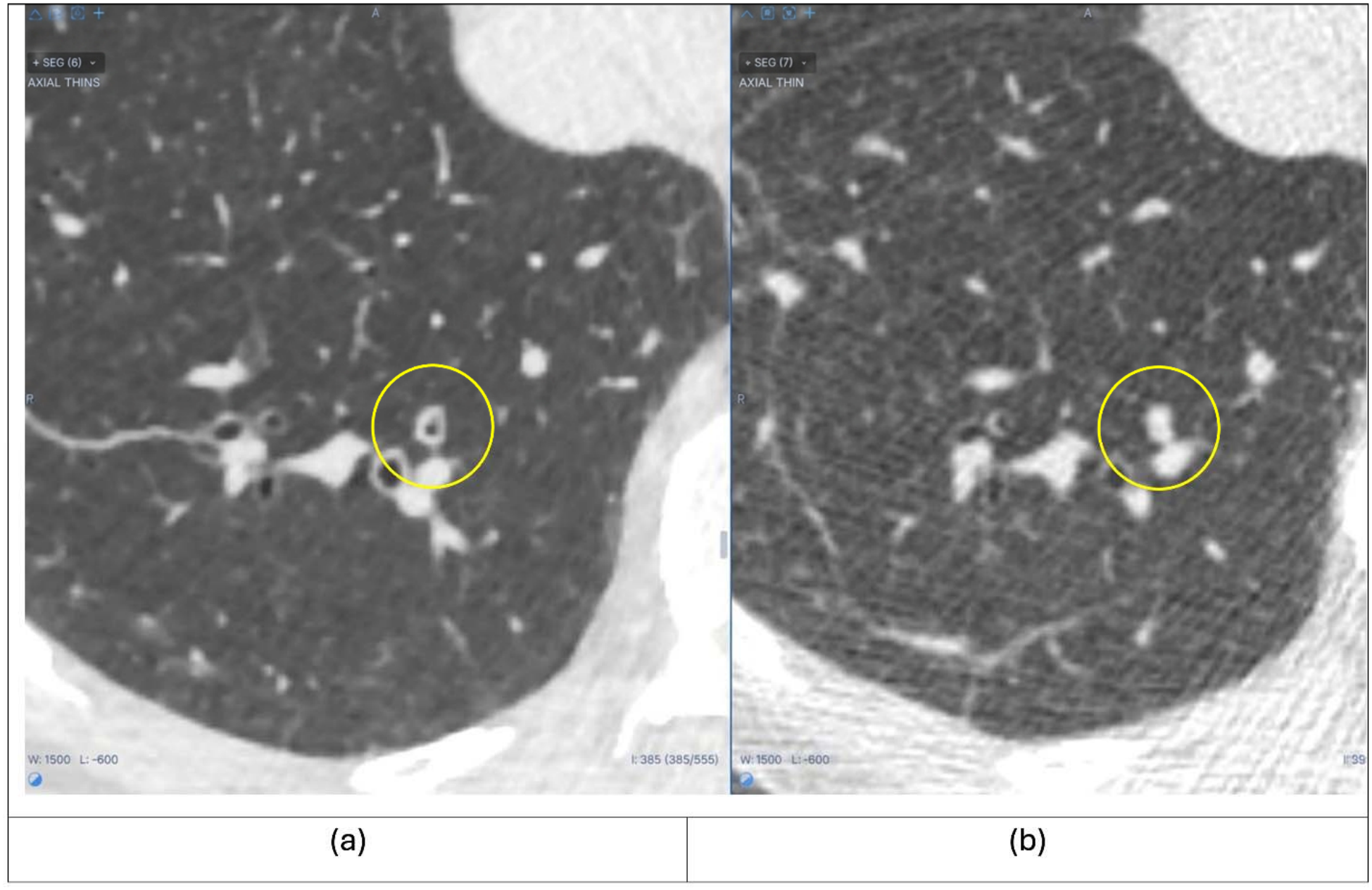
A false positive identified by the AIRS-NSC algorithm. The central axial slice of the nodule is shown in both images; there were 546 days between the first (a) and second (b) CT scan. The radiologist labeled this as a mucoid impaction, while the AIRS-NSC algorithm considered it a new nodule.

The detection performance for nodules on a follow-up scan that were marked on a previously read prior scan (**Table 3**, part A) is higher than that for nodules noted for the first time on the follow-up scan (**Table 3**, part B). This is because the algorithm registers the prior scan to the follow-up scan and picks up lower confidence detections at the registered location on the follow-up scan, to achieve improved sensitivity.

The 835 confidently assessed follow-up scans contained 251 clinically significant nodules with an average diameter ≥ 4mm on both the baseline and follow-up scans. Out of these, AIRS successfully detected and matched 245 (97.6%) and matched them correctly on the follow-up scan. The remaining 6 nodules were not detected by AI on the follow-up scan. During this retrospective study evaluation, we also observed that AI had correctly matched 7 nodules that the radiologist had matched incorrectly.

**Table 4** summarizes the independent reasons AIRS-NSC assigned 171 examinations to the low-confidence category. The most frequent reason was an unusually large number of newly identified nodules or other abnormalities (73/171, 42.7%), followed by image registration failure (32/171, 18.7%). **Figure 6** shows a case where the lung volume of the screening participant increased significantly from one scan to the next, causing a low-confidence analysis assessment.

**Figure 6:**
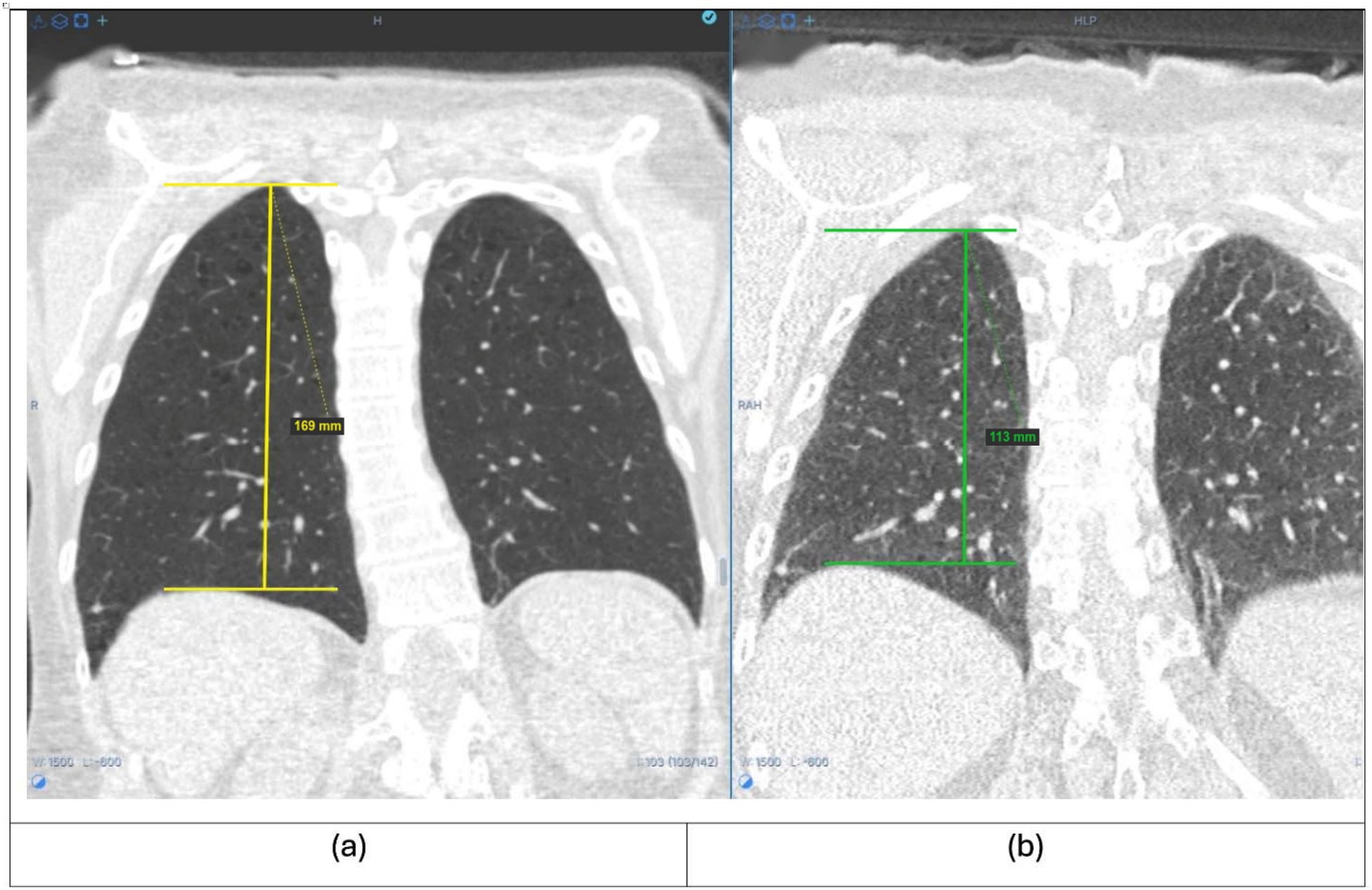
Example of a case that the AIRS-NSC algorithm reported as low confidence. This w**as** due to a change in the lung volume. The first scan (a) had a lung height of 169 mm compared to 113 mm on the second scan (b). There were 373 days between the two scans.

**Table 4:** Reasons AIRS-NSC provided for low-confidence classifications.

| **Reason** | **No. (%)** |
|---|---|
| Unusually numerous new nodules/abnormalities | 73 (42.7%) |
| Possible lower fidelity registration due to large lung volume difference over time | 32 (18.7%) |
| Resolved nodule candidates | 27 (15.8%) |
| Part-solid nodules | 23 (13.5%) |
| Incomplete lung coverage | 13 (7.6%) |
| Lung lobe segmentation failure | 3 (1.8%) |
| Total | 171 (100.0%) |

## Discussion

The principal finding of this study is that AIRS-NSC can reliably establish the absence of clinically significant lung nodule change in approximately 47.6% (479/1,006) of lung cancer screening CT examinations while missing significant nodule change examinations in .1% (1/1,006) of these scans. Post-study analysis also revealed that the single missed examination with a significant lung nodule change can be easily corrected using the already calculated AIRS-NSC study data. Thus, the absence of significant nodule change could potentially be established without detailed radiologist reassessment in nearly 50% of examinations. These results were obtained using an independent clinical dataset not used in algorithm development.

A distinguishing feature of AIRS-NSC is its design for primary reading rather than as an adjunct to radiologist interpretation. Primary reading requires determining when computational assessments are sufficiently reliable that detailed radiologist reassessment is unnecessary. AIRS-NSC establishes confidence in individual computational processes, including image registration, segmentation, nodule detection, longitudinal matching, and size change assessment, rather than simply assigning a probability to a final classification. Decision transparency is also critical to supporting radiologist understanding. AIRS-NSC provides data to the radiologist when a low-confidence analysis is identified. This data includes the high-level reason for the low-confidence determination, the computational processes that caused this determination (e.g. lung and lobe segmentation), and any supporting quantitative data.

In developing AIRS-NSC, particular emphasis was placed on establishing confidence in the individual computational processes required to determine whether significant nodule change had occurred. The designation of high or low-confidence is intended to reflect the reliability of the underlying computational assessments rather than simply the probability assigned to a final classification. Previous investigations undertaken during the development of AIRS-NSC have demonstrated that computational errors can be disproportionately concentrated within a relatively small subset of determinations identifiable as having low-confidence.

The single incorrect high-confidence determination of no significant change in the present study illustrates the importance of a confidence and transparency driven approach. The error was attributable to incorrect segmentation of a nodule near the diaphragm, resulting in a measured volume below the relevant threshold. Identification of the underlying cause provided a specific direction for further algorithm development, and the segmentation problem has subsequently been addressed in a newer version of AIRS-NSC. Of equal importance, however, is understanding why the confidence assessment did not identify the uncertainty associated with this segmentation. Improvement in either the segmentation process or the recognition of uncertainty associated with segmentation could reduce the likelihood of this issue in the future. The ability to investigate errors at this level provides a mechanism for the systematic improvement of primary reading systems.

The clinical consequences of incorrect determinations of significant change and no significant change are substantially different. An incorrect high-confidence determination of an examination with significant change could result in an important finding going unrecognized, whereas incorrectly identifying significant change when there is no change results in radiologist review. Consequently, the observed specificity of 65.7% (478/728; 95% CI, 62.1%–69.1%) among high-confidence examinations relative to original clinical interpretations should not be interpreted in the same manner as the specificity of a conventional diagnostic test. The principal performance measures are the reliability of high-confidence no-significant-change determinations and the proportion of examinations for which such determinations can be made. These measures must be considered jointly to establish clinical utility.

Precedent for automated primary reading includes the 1998 FDA approval of a cervical cytology screening system permitting up to 25% of successfully processed slides to undergo no further human review and more recent investigations of selective automation in mammography (27). Unlike complete omission of human review, AIRS-NSC assumes responsibility for a specific component of interpretation. Given the repetitive nature of longitudinal lung cancer screening, reliably establishing the absence of significant nodule change could substantially reduce interpretive workload. Selective automation of individual interpretive tasks provides a practical pathway for introducing AI primary reading without requiring reliable performance across all aspects of radiologic interpretation.

In conclusion, this validation study demonstrates that AIRS-NSC can identify a substantial proportion of lung cancer screening CT examinations for which the absence of clinically significant nodule change can be established with a high degree of reliability. Equally important, among examinations referred for radiologist review due to change, AIRS-NSC identified new nodules (16.9% of scans) that were missed. The incorporation of computational confidence and transparency into the design of AIRS-NSC provides both a basis for the selective introduction of primary reading and a mechanism for its continued improvement. These findings suggest that AI primary reading offers the potential not only to substantially reduce the need for detailed radiologist reassessment but also to improve the quality of radiologic interpretation.

Ultimately, the ability of AI to determine when human interpretation is unnecessary may be as important to the future of medical imaging as its ability to perform the interpretation itself.

## Data Availability

All data produced in the present study are available upon reasonable request to the authors

## Notes

### Competing Interest Statement

Ricardo Avila is the CEO and has ownership of Accumetra, LLC and Paraxial, LLC. He is a named inventor on a number of patents and patent applications applicable to CT imaging and CT lung cancer screening.
Karthik Krishnan is an independent consultant that supports Paraxial, LLC and Accumetra, LLC.
Abhishek Markad is an independent consultant that supports Paraxial, LLC.
Domenic DiNatale is the President and owner of Intellitech Solutions.
Dr. David Yankelevitz is a named inventor on a number of patents and patent applications related to the evaluation of chest diseases including measurements of chest nodules. Dr. Yankelevitz has received financial compensation for the licensing of these patents. In addition, he is a consultant and co-owner of Accumetra, a private company developing tools to improve the quality of CT imaging. He is on the advisory board and owns equity in HeartLung a company that develops software related to CT scans of the chest. He is on the medical advisory board of Median Technology that is developing technology related to analyzing pulmonary nodules and is on the medical advisory board of Carestream, a company that develops radiography equipment. He is also on the advisory board for LungLife AI.
Dr. Henschke is also an inventor of the patents and pending patents owned by Cornell Research Foundation (CRF). As of April 2009, she has divested herself of all royalties and other interests arising from these.
Others: None

